# Predictive performance is not enough to identify cancer biomarkers

**DOI:** 10.64898/2026.12.18.26370845

**Authors:** Bradley Segal, Joshua Fieggen, Greg Simond, Danielle Belgrave, David Clifton, Lei Clifton

## Abstract

**Background:** Cancer biomarker discovery yields many candidates, yet few reach clinical practice. Predictive models are used to prioritise proteins, but accurate prediction does not establish biological relevance.

**Methods:** We benchmarked four modelling approaches for 15 incident cancers using plasma proteomic data from 52,995 UK Biobank participants. We compared Cox and ridge regression, boosted trees, and ProLM, a proteomic foundation model used as a pretrained embedding, on prediction, stability and concordance of protein selections, and external biological evidence. We developed PyPlasmode, a Python library for simulating outcomes from specific proteins while preserving the correlation and missingness of the data, allowing direct tests of whether a modelling and explainability approach identifies the proteins driving a signal.

**Results:** Predictive performance did not determine protein identification. While methods achieved similar median areas under the receiver operating characteristic curve (AUC; 0.694–0.738), the median overlap in top 20 proteins was less than half between regression and boosted trees, and ProLM selected a largely distinct set. Nor did stable selection indicate identification: ProLM’s top-20 selections were as stable as ridge regression’s, yet shared a median of 35% of proteins between cancers. In simulations at a hazard ratio of 3.0, Cox recovered 96.7%, 65.0%, and 70.0% of sparse, correlated, and distributed signals, while frozen ProLM’s recovery remained below 10%. Increasing the event rate tenfold improved recovery of correlated and distributed signals in regression by about 30 percentage points, while AUC improved by at most 0.031. Panels of the proteins driving the simulated risk outperformed full proteome models, yet selected panels could capture part of that risk without including them. Regression and boosted tree selections were enriched by 1.4 to 1.6 percentage points for targets of approved or late-stage cancer therapeutics, driven by myeloma.

**Conclusions:** High predictive performance and stable selection do not show that a method has identified the proteins that drive risk. Before advancing a selection, researchers should test their modelling and explainability pipeline on outcomes simulated from known proteins in their own data, at the expected effect size and event rate, using tools such as PyPlasmode. New methods should be evaluated on identification as well as prediction.

## 1. Introduction

Cancer biomarkers hold the promise of detecting disease earlier, guiding treatment, and revealing biological processes that can be targeted. However, fulfilling this promise requires determining which discoveries are worthy of the efforts required to develop an assay, investigate a mechanism, or test an intervention. Few biomarkers make this transition. For example, of 2,437 biomarkers identified for breast cancer recurrence, only 23 were recommended for clinical use (Savva et al., 2024) and a review of colorectal cancer identified 2,910 diagnostic biomarkers, of which only four were approved for patient care (Baggaley et al., 2025). As the number of biomarker discoveries increases, researchers need evidence to help them prioritise candidates prior to committing to their experimental and clinical evaluation.

Proteins are especially valuable candidates because they perform and regulate cellular functions and make up most established drug targets (Santos et al., 2017). The abundance of proteins can link a measurable change in disease risk to the processes that cause disease. Targets with human genetic evidence have higher success rates in drug development (King et al., 2019), so the biological basis for target selection is important even before a treatment enters clinical testing. Genetic analyses of circulating proteins have used this connection to prioritise therapeutic targets for cancer (Smith-Byrne et al., 2024).

Population-scale plasma proteomics enables the extension of this opportunity to pre-diagnostic measurements. The UK Biobank provides baseline samples linked to long-term health records (Sudlow et al., 2015), and its proteomic resource enables the study of thousands of proteins across numerous diseases (Sun et al., 2023). Associations between proteins and cancer have been identified more than seven years before diagnosis (Papier et al., 2024), and small sets of proteins can predict a wide range of incident conditions (Carrasco-Zanini et al., 2024). In myeloma, these predictive proteins include receptors involved in plasma cell biology and therapeutic development (Fieggen et al., 2025), linking early risk prediction to actionable biological processes.

Translating these measurements into a list of proteins for investigation requires both a predictive model and a method to explain its predictions. Regression offers a relatively simple way to describe risk, while more flexible models can capture non-linear relationships and interactions. The potential to detect signals missed by simpler models drives the adoption of this additional complexity, though the predictive value of such models varies across diseases (Smith et al., 2025). Foundation models incorporate knowledge learned prior to modelling a specific disease. ProLM, for instance, is pretrained on protein measurements alongside sequence features and known protein relationships (Qiu et al., 2026); a representation that already encodes protein relationships may allow a model to extract more information from the limited cases available for a rare cancer. Each of these approaches can rank proteins based on their importance to predictions, resulting in multiple plausible paths from the same proteome to a list of biomarkers.

Predictive performance seems like a natural way to choose between them. However, multiple models can have similar performance on the same outcomes while relying on different features, a phenomenon known as the Rashomon effect (Fisher et al., 2019). One model may directly use a protein while another captures similar information through its correlates. Thus, choosing the most accurate model does not ensure that its top proteins are the most biologically informative. Repeating the analysis can test whether these selections are stable (Nogueira et al., 2018), but stability alone cannot determine if a protein is merely tracking a disease process or actively contributing to it. In patient data, where the true underlying mechanisms are not fully understood, a convincing prediction and plausible explanation can be hard to distinguish from a meaningful biological finding.

We compared four different modelling approaches across 15 incident cancers to assess how the choice of model affects the evidence for advancing a biomarker. Comparing predictive performance and repeated protein selection, we assessed whether the same methods were favoured for both predictive performance and ranking reproducibility. We subsequently developed PyPlasmode to simulate outcomes based on specific proteins within the observed proteome to benchmark selection against a known truth. We contextualised cancer selections with existing biological knowledge via therapeutic and genetic evidence. Overall, these analyses assess not just if a model can predict cancer, but if the explanations it provides are a reliable basis for follow-up, separating two uses of a selection: a concise panel that preserves predictive information and proteins that are worth following up as potential targets.

## 2. Methods

The benchmark evaluates how well each method can predict cancer, what proteins it prioritises, and if these are the proteins that drive risk (Figure 1). The first two questions are answered based on observed cancer outcomes, while the third is based on simulated outcomes with known risk-driving proteins.

**Figure 1.**
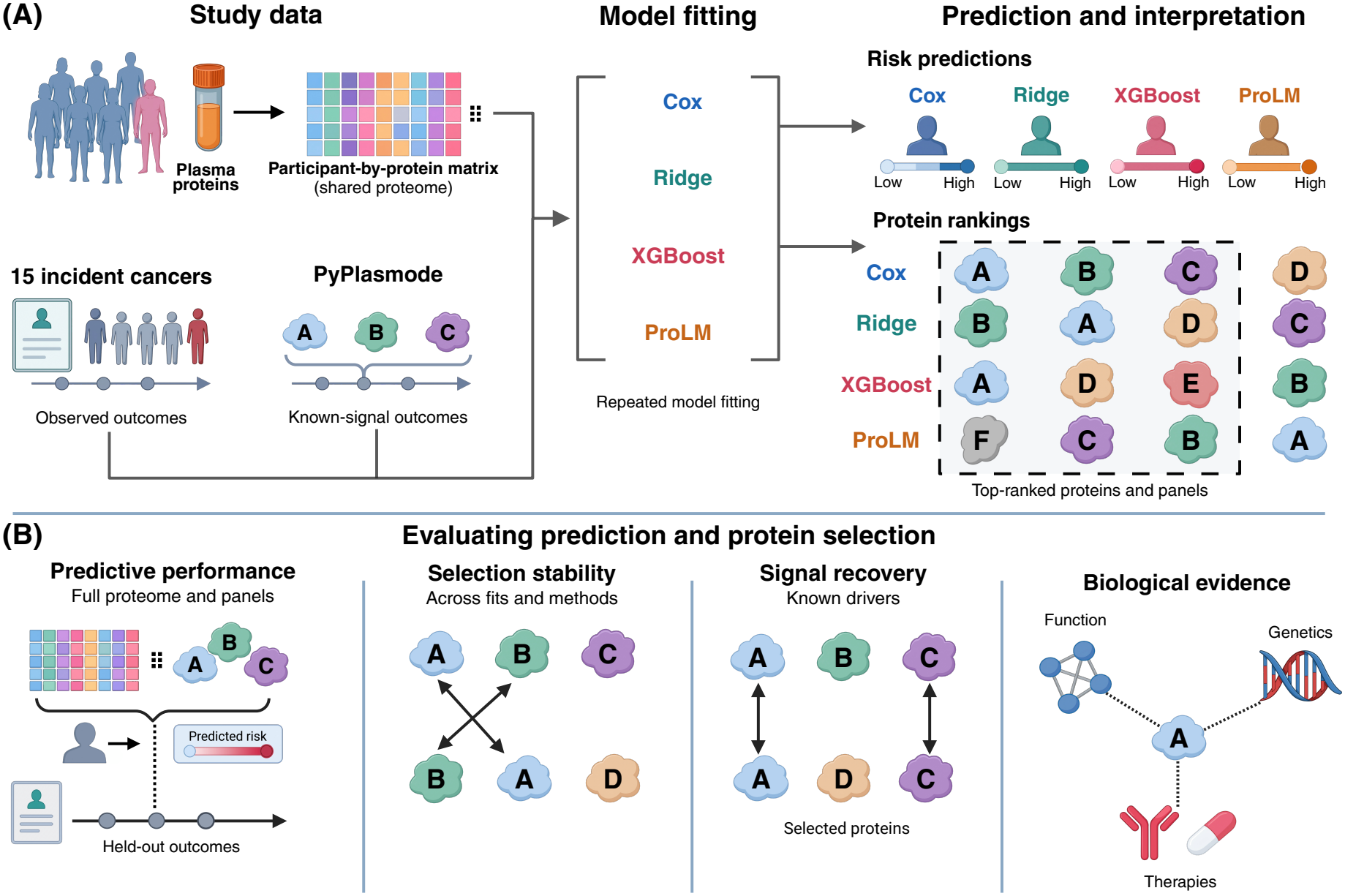
Evaluating models for biomarker discovery. **(A)** Regression, boosted trees and ProLM each produce risk predictions and protein rankings from the proteome. Cancer outcomes allow comparison of prediction and repeated selection, but the proteins responsible for those outcomes are unknown. In PyPlasmode, specified proteins generate new outcomes within the observed measurements, allowing each method’s selections to be compared with the proteins used to generate the risk. **(B)** Predictive performance, selection stability, recovery of those known proteins and external biological evidence provide complementary grounds for follow-up. The comparison separates the usefulness of a panel from the evidence for investigating its individual proteins.

### 2.1 Study design and population

We used data from 52,995 UK Biobank participants with available plasma proteomics (2,923 proteins measured with Olink assays) (Sun et al., 2023), baseline age and sex measurements, and linked cancer outcomes (Sudlow et al., 2015). Cancer cases were identified from cancer registry and hospital records and grouped by anatomical site or haematological type (Supplementary Table S1). For each cancer, we excluded participants with a diagnosis prior to or within 6 months of baseline. We followed the remaining participants from six months after baseline until their first diagnosis of that cancer, with censoring at death, loss to follow-up, or end of record (Supplementary Section S1). We included only female participants for breast, ovarian, and uterine cancers, and only male participants for prostate cancer. All other eligible participants were included without control sampling. The benchmark covers 15 cancers (Supplementary Table S2), each with at least 80 events within 10 years in the training set.

Participants were randomly split into training (70%), validation (15%), and test (15%) sets. All methods used the same data splits. We used Cox regression to model time-to-diagnosis. All other models predicted cancer within 10 years, and therefore could not include participants without cancer who were censored before 10 years, which was 4.1–7.6% of the training population for each cancer (Supplementary Table S2). All models used proteins, age, and sex as input features, but only proteins were ranked. We also trained a Cox model using only age and sex to assess the added value of proteins.

### 2.2 Models and protein rankings

For each method, we considered the full pipeline that a researcher would typically use, i.e., both the model and the importance metric. This is because we want to benchmark the list of proteins a researcher would obtain in practice. To check that differences between lists did not arise from the importance metrics alone, we also ranked all four models by permutation importance in four cancers.

We considered regularised Cox regression with an elastic net penalty (Cox, 1972; Pölsterl, 2020; Simon et al., 2011) and ridge logistic regression with an L2 penalty. The penalisation parameter was selected using 5-fold cross-validation on the training data using Uno’s concordance for Cox (Uno et al., 2011) and the area under the receiver operating characteristic curve (AUC) for ridge. The proteins were ranked based on the absolute value of the standardised coefficients.

XGBoost was used to train gradient boosted trees (Chen and Guestrin, 2016). The hyperparameters were selected from 50 random configurations using a 3-fold cross-validated AUC (Supplementary Section S2). The proteins were ranked based on the mean absolute TreeSHAP contribution to the validation set predictions (Lundberg et al., 2020).

ProLM is a transformer model pretrained on the plasma proteome of 15,499 UK Biobank participants. It uses sequence features of each protein and known relationships between proteins from the STRING database (Qiu et al., 2026; Szklarczyk et al., 2025). We used ProLM as a pretrained embedding. The released encoder was frozen and used to extract features from the 2,885 proteins used by the model for each individual. For each cancer, we then trained a ridge logistic regression model on these features along with age and sex, similar to the ridge model described above. The proteins were ranked based on integrated gradients, which tracks how the prediction changes from the training mean proteome to the individual’s proteome to attribute the prediction to the proteins (Kokhlikyan et al., 2020; Sundararajan et al., 2017). We took the mean absolute value of the integrated gradients for 512 validation individuals. The original ProLM evaluation fine-tuned the last 8 layers of the encoder for each disease (Qiu et al., 2026). We compare the fine-tuned and frozen encoders, both with a linear classifier, for two cancers in Supplementary Section S3 (Supplementary Table S3).

### 2.3 Prediction and repeated fitting

To evaluate the robustness of the results to training data variations, we refitted each method 20 times for each cancer. Each refit involved subsampling 80% of the training set and rerunning hyperparameter selection.

We assessed predictive performance on the test set using the time-dependent AUC at 10 years. This metric compares individuals diagnosed with cancer within 10 years to those who remain cancer-free at 10 years, accounting for censoring (Heagerty et al., 2000). This approach enables a fair comparison between survival and classification models. We report the median AUC across the 20 refits. To compare a method with the age and sex model, we calculated the median of the paired differences in AUC across the refits, with 95% confidence intervals (CIs) derived from 1,000 bootstrap samples of the test set.

### 2.4 Protein-selection stability and agreement

Given that subsequent studies may focus on a limited number of proteins, we compared the top 20 proteins selected by each model fit. The top 20 list only included proteins with non-zero importance and could thus be shorter (Supplementary Section S4).

We quantified the stability of protein selection across the 20 refits for a given cancer, adjusting for chance agreement (Nogueira et al., 2018):

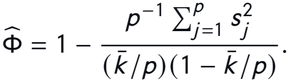

where *p* is the total number of proteins, 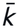 is the average number of proteins selected, and 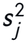 is the variance in the selection of protein *j* across the 20 refits. Stability is 0 when agreement is at the level expected by chance and 1 when every refit selects the same list. We estimated 95% CIs using a leave-one-out approach, omitting one refit at a time.

To compare methods, we consolidated the refits into a single consensus list per method and cancer. Proteins were ranked by their selection frequency, with ties broken by median rank. We then calculated the concordance between two methods as the number of proteins common to their consensus lists divided by the size of the smaller list. Additionally, we assessed the overlap between the top 20 proteins selected for different cancers by the same method, considering all 105 pairs that can be formed from the 15 cancers. This analysis helps identify methods that produce cancer-specific protein selections rather than generic lists.

### 2.5 Identification in simulations

The proteins driving risk in the observed cancers are unknown, so we cannot label the ranking as correct or incorrect. Plasmode simulation overcomes this challenge by retaining the observed proteomes and simulating new outcomes based on proteins we choose (Gadbury et al., 2008; Schreck et al., 2024). We refer to these proteins as generating proteins and the fraction of them recovered in the top 20 by a method as the recovery. We performed the simulations using PyPlasmode on the same participants and the same train, validation, and test splits.

We defined a participant’s risk using a generating score: the sum of the standardised measurements of the generating proteins, each given equal weight and a positive or negative sign at random. The simulated event hazard increased by a fixed hazard ratio for each standard deviation of the generating score. No other factors, including age and sex, contributed to the risk. We calibrated the 10-year risk to 0.48%, similar to the median risk across the cancers, and randomly censored 5% of participants.

We followed good practice guidelines for simulation study design by varying signal structure and strength and including null outcomes (Morris et al., 2019). Sparse signal outcomes were based on five weakly correlated proteins (absolute Spearman correlation of at most 0.20 between any two). Correlated signal outcomes were based on five proteins, each from a different group of highly correlated proteins (absolute correlation of at least 0.70 between any two members), such that every protein had strong measured correlates. Distributed signal outcomes were based on ten proteins belonging to the same functional module, defined as a cluster of densely connected proteins in the STRING network (Leiden clustering of relationships with a combined score of at least 700 (Traag et al., 2019); Supplementary Section S5). These structures represent different ways a disease process may appear in the plasma proteome: as a few proteins that vary independently of the rest, as proteins that are co-released or co-regulated, or as a pathway where each member has a small effect. For each signal structure we simulated 36 outcomes: 12 sets of generating proteins, with no protein shared between sets within a structure, each simulated at hazard ratios of 1.5, 2.25 and 3.0. Three null outcomes were simulated without any signal. We fitted each method once for each of the 111 simulated outcomes.

The AUC of the generating score reflects the maximum achievable discrimination if the source of risk is known.

We computed the recovery as the fraction of five generating proteins selected for sparse signals, the fraction of five correlated groups (any member) selected for correlated signals, and the fraction of ten generating proteins selected for distributed signals. We note that some proteins may be selected by chance, particularly if they belong to large correlated groups. To account for this, we also report the recovery above chance, calculated as the recovery minus the expected recovery for random lists of the same length and composition (Supplementary Section S5).

We performed three additional analyses to disentangle identification from prediction. To determine if increasing the number of events improves identification once prediction plateaus, we repeated the simulations for Cox and ridge at a hazard ratio of 3.0 with 10-year risks of 0.5%, 2%, and 5%. To compare methods at the same level of prediction, we matched fits of two methods on the same outcome with test AUCs within 0.025 of each other. To assess if agreement between methods indicates a correct selection, we considered the proteins selected by one, two, or all three of Cox, ridge, and XGBoost and computed the fraction that were generating proteins or members of a generating group.

### 2.6 Panel performance

A panel of 20 proteins selected by a given method may have good predictive performance regardless of whether it contains the proteins driving risk. To quantify the information content of a panel independently of the model that produced it, we fitted a ridge logistic regression model including age and sex to each method’s consensus panel for each cancer and compared the test AUC to that of the ridge model on all proteins. We obtained CIs by bootstrapping the test participants. In the simulations, we repeated this for each method’s panel and for a panel of the generating proteins (representing the optimal scenario where the correct proteins are known). We also quantified the extent to which a panel reconstructs the generating score by computing the *R*^2^ in test participants of a linear regression model of the score on the proteins in the panel and comparing this to 1,000 random panels.

### 2.7 External biological evidence

We sought to determine if the proteins selected by each method were already implicated in the corresponding cancer through evidence not used in the model. We used the Open Targets Platform release

26.06 (Buniello et al., 2025) to map each assay to its gene and identified two types of evidence. Clinical evidence indicates that the protein is targeted by a drug approved or in phase III/IV trials for that cancer. Genetic evidence indicates that the gene is assigned to a cancer genetic association by the Open Targets locus-to-gene model (Mountjoy et al., 2021).

To avoid bias towards well-studied proteins or common cancers, we compared the number of supported selections for each method across all 15 cancers to a null distribution by permuting associations between proteins and cancers while retaining the number of associations for each protein and cancer (Strona et al., 2014). Enrichment was computed as the difference between the fraction of supported selections observed and the mean fraction across the permuted data (9,999 permutations from each of 20 independent runs). The randomisation *P* values were Benjamini–Hochberg corrected (*q*) (Benjamini and Hochberg, 1995) across the eight comparisons made, four methods by two types of evidence (Supplementary Section S6).

### 2.8 Ethics

UK Biobank obtained informed consent from participants. The analysis used data accessed under application 83801.

## 3. Results

### 3.1 Cohort and endpoint spectrum

Our analysis included 52,995 participants (mean age 56.8 years, standard deviation 8.2; 28,567 (53.9%) female) with a median follow-up time of 13.2 years (interquartile range 12.5–14.0). The number of events per cancer ranged from 160 for ovarian cancer to 1,485 for prostate cancer, with 18 to 145 events occurring in the test set (Figure 2A; Supplementary Table S2).

**Figure 2.**
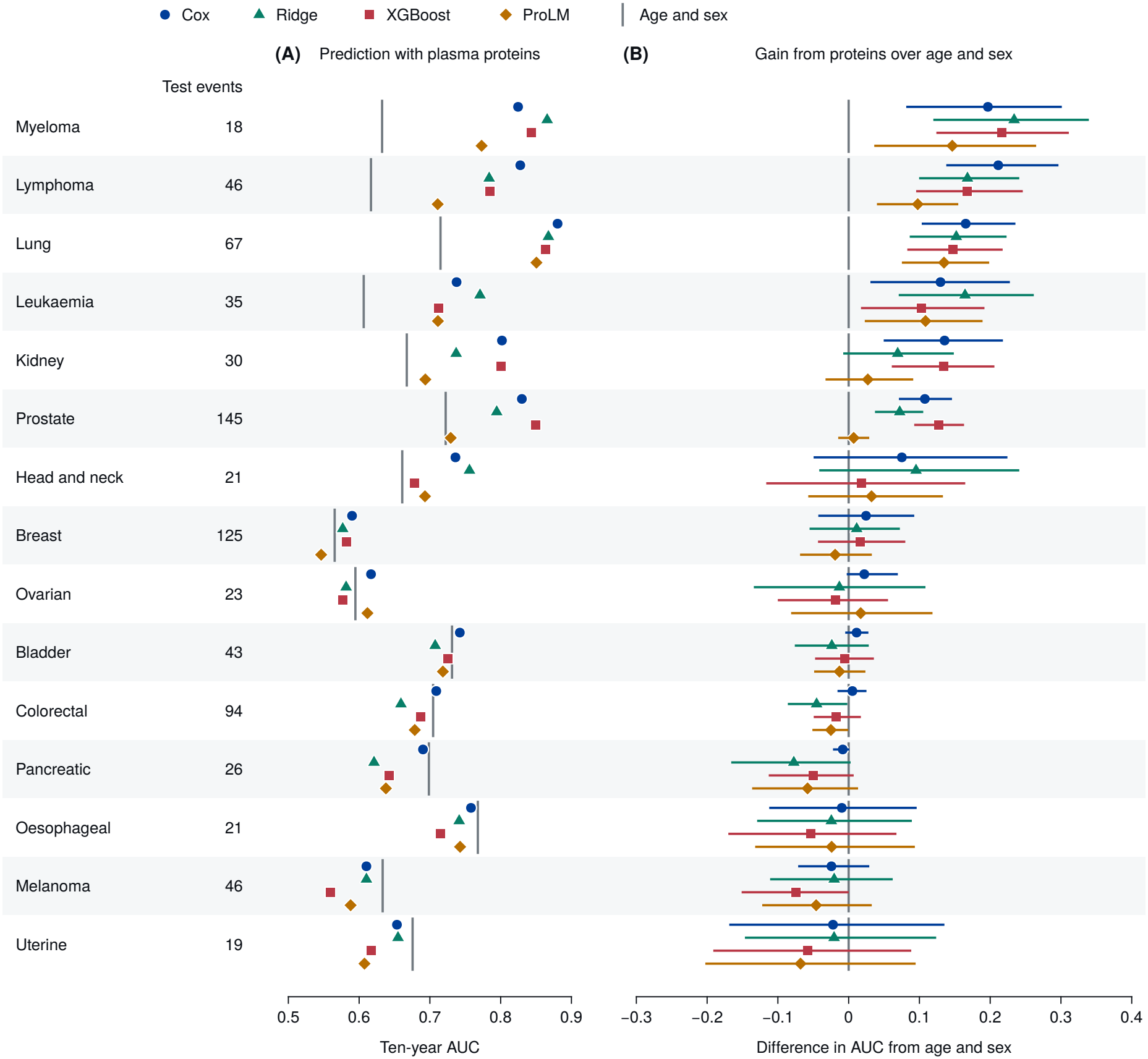
Plasma proteins improve prediction over age and sex for some cancer types. **(A)** Median ten-year AUC across 20 refits for each method in test participants. Grey ticks correspond to a Cox model with only age and sex. Numbers indicate the number of test events by ten years. Cancer types are ordered by the largest improvement over age and sex. **(B)** Median paired difference in AUC between each method and the age and sex model with 95% CI from resampling test participants.

### 3.2 Prediction varies across cancers and methods

Prediction performance varied more across cancers than across methods (Figure 2A; Table 1). The median AUC across the 15 cancers was 0.738 for Cox, 0.737 for ridge, 0.712 for XGBoost and 0.694 for ProLM. However, the AUC for any given method varied widely, ranging from below 0.60 for some cancers to above 0.85 for others. Across cancers, neither the more flexible model (XGBoost) nor the pretrained model (ProLM) had a higher median AUC than the regression models.

**Table 1.** Prediction and selection stability across 15 cancers. Median and range across cancers of the ten-year AUC and of the stability of the top 20 proteins.

| Method | Median AUC | AUC range | Median top-20 stability | Stability range |
|---|---|---|---|---|
| Regularised Cox | 0.738 | 0.590–0.880 | 0.504 | 0.087–0.744 |
| Ridge logistic | 0.737 | 0.577–0.867 | 0.466 | 0.340–0.857 |
| XGBoost | 0.712 | 0.559–0.863 | 0.347 | 0.069–0.574 |
| Frozen ProLM | 0.694 | 0.546–0.851 | 0.583 | 0.347–0.706 |
| Age and sex only | 0.667 | 0.565–0.768 | – | – |

Considering that the median AUC for age and sex alone was 0.667, we investigated the added value of incorporating protein data. The 95% CI for the AUC improvement over age and sex was above zero for six cancers with Cox, five with ridge, six with XGBoost, and four with ProLM (Figure 2B). All methods showed improvement over age and sex in leukaemia, lymphoma, and myeloma, with a median AUC improvement of 0.197 for Cox. However, among the 12 solid cancers, only lung, kidney, and prostate cancer showed an improvement with any method (Figure 2B), and the median AUC improvement for Cox across all 12 was 0.017.

### 3.3 Model choice changes the selected proteins

Refitting a method changed the proteins it ranked highest (Figure 3B; Table 1). Ridge and ProLM always returned 20 proteins, while Cox returned fewer than 20 in 114 out of 300 fits and 0 in 17 (Supplementary Section S4).

**Figure 3.**
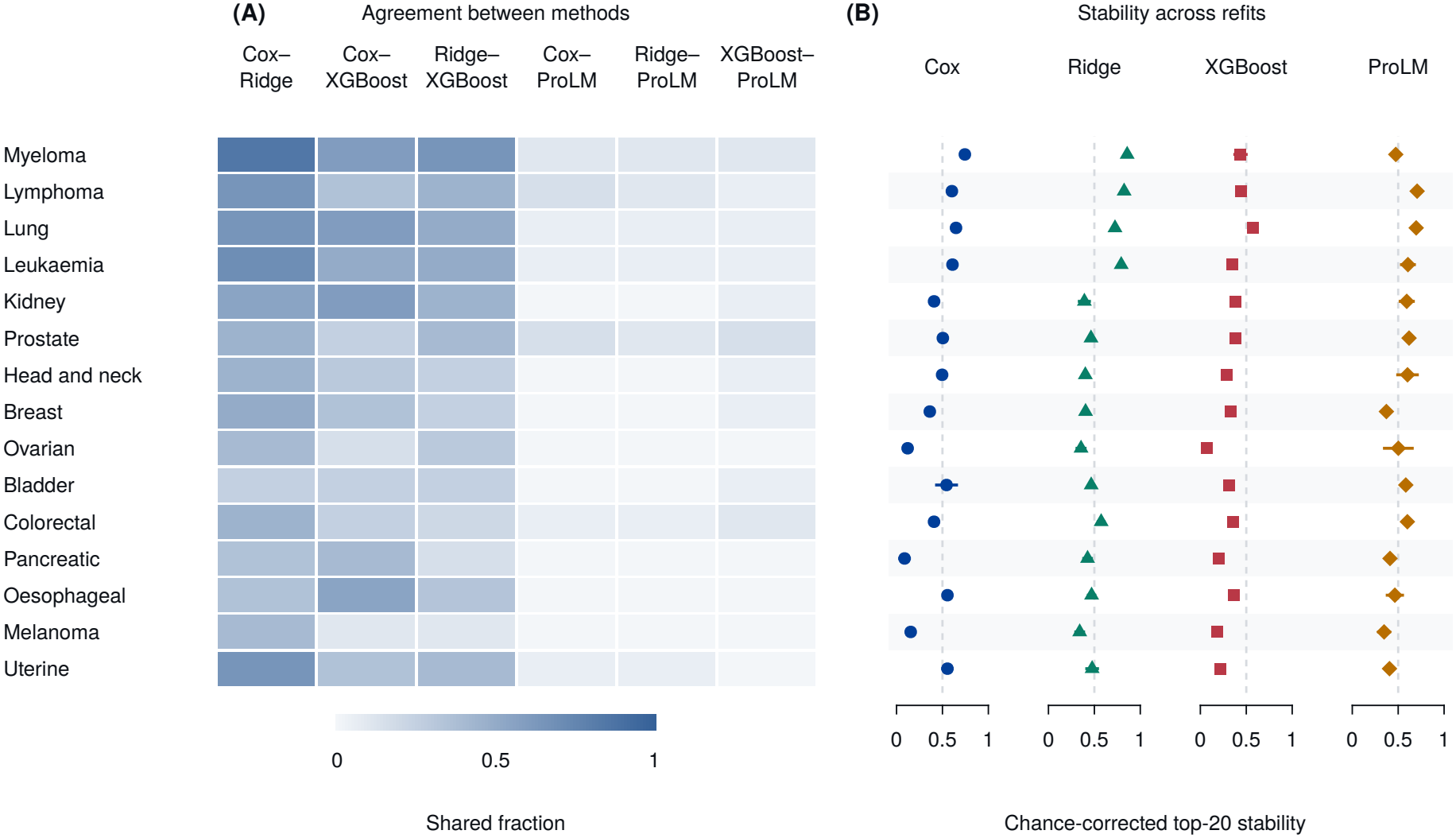
The selected proteins depend on the method, and methods agree more where proteins add most to age and sex. **(A)** Fraction of the top 20 proteins shared between the consensus lists of two methods for the same cancer. **(B)** Stability of the top 20 proteins of each method across 20 refits, where 0 means lists no more similar than by chance and 1 the same list every time; bars are 95% intervals from leaving out one refit at a time and dashed lines mark 0.5. Cancers are in the order of Figure 2, from the largest to the smallest gain over age and sex.

Changing the method also changed the list. For the same cancer, the consensus top 20 of Cox and ridge overlapped by a median of 45%, Cox and XGBoost by 35% and ridge and XGBoost by 33%; ProLM overlapped by 0–5% with each of them (Figure 3A). With permutation importance for all four models, the overlap of ProLM with the other methods rose only to about the level expected by chance (Supplementary Table S6). Both the stability and the agreement between methods were higher in the cancers where the proteins added more to age and sex. Across the 15 cancers, the Spearman correlation with the gain in AUC was 0.40–0.80 for stability and 0.49–0.79 for agreement, depending on the method (Supplementary Table S5).

A stable list is only informative if it depends on the outcome. For Cox, ridge and XGBoost, it did: a method’s lists for two different cancers overlapped by a median of 0, 0 and 1 out of 20 proteins across the 105 pairs of cancers. The lists of ProLM were as stable as those of ridge (median difference within cancers, ProLM minus ridge, -0.006). However, they overlapped by a median of 7 out of 20 proteins between cancers, and 5–6 with simulated outcomes whose generating proteins were unrelated to any cancer (Supplementary Table S7). Stability across refits can thus be a result of a ranking that is insensitive to the outcome.

### 3.4 Protein recovery depends on how the signal is distributed

We next used simulations to test whether the differences in selection mattered when the source of risk was known. We found that recovery was dependent on the signal strength and structure (Figure 4A). For a hazard ratio of 1.5, Cox recovered on average 20.0% of the generating proteins for sparse signals, 6.7% of the groups for correlated signals, and 5.8% of the generating proteins for distributed signals. For a hazard ratio of 2.25, where the AUC of the generating score (0.715–0.721) was in the range of the cancer models, it recovered 76.7%, 40.0%, and 37.5%, and for a hazard ratio of 3.0, it recovered 96.7%, 65.0%, and 70.0%. Ridge was close behind (90.0%, 58.3%, and 59.2% for a hazard ratio of 3.0) and XGBoost was lower (81.7%, 50.0%, and 42.5%). ProLM recovered 5.0%, 8.3%, and 0.8% for a hazard ratio of 3.0 (Supplementary Table S8). Thus, recovery was highest when the risk came from a few weakly correlated proteins. It was lower when the generating proteins had strong measured correlates, even though selecting any member of a group counted as recovery, because other correlated proteins still carried part of the risk and took places in the list. It was also lower for distributed signals, where the same hazard ratio was spread over ten proteins of a module instead of five, so each protein had a smaller effect of its own.

**Figure 4.**
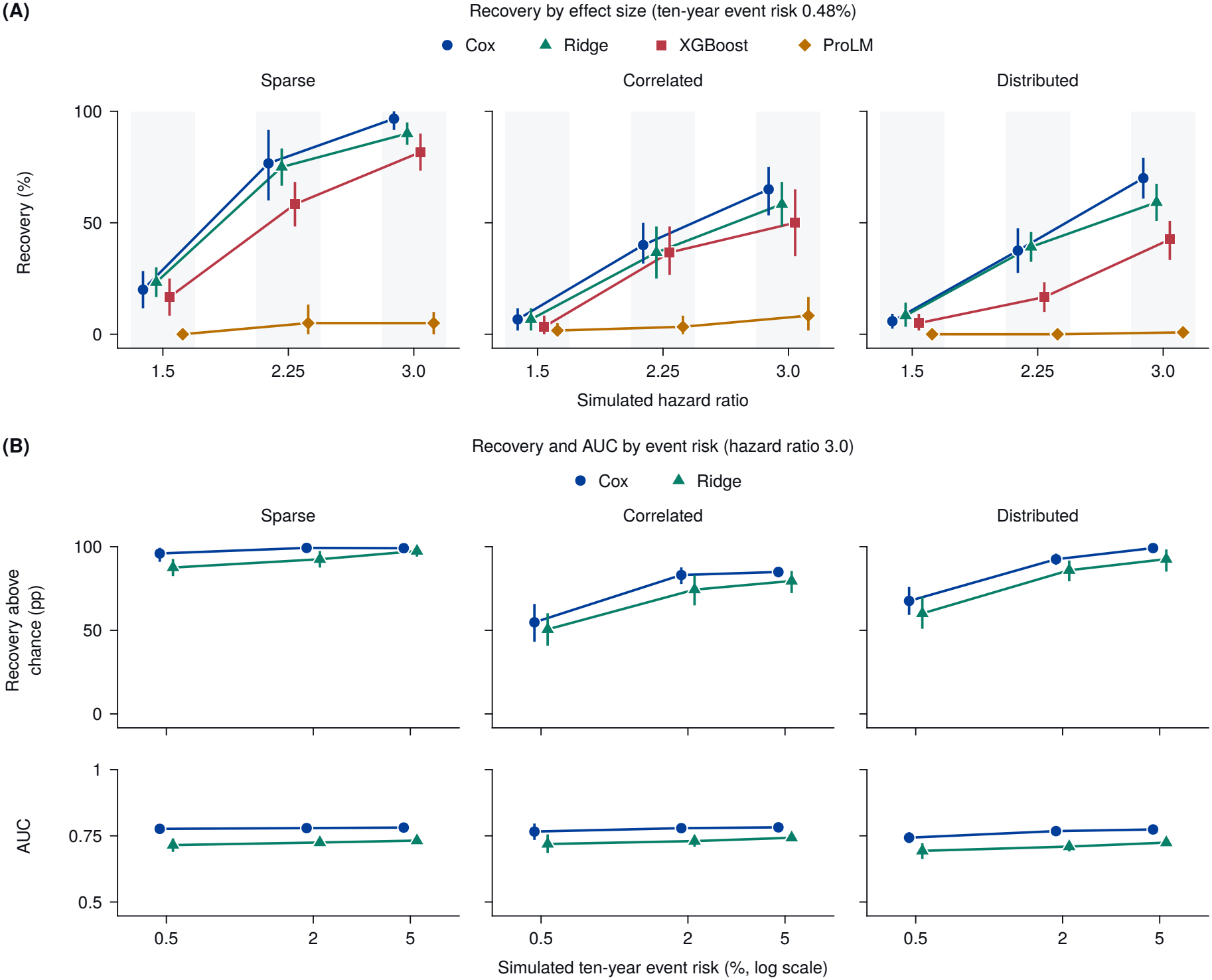
Identification depends on signal structure and number of events, and is not reflected in prediction performance. **(A)** Recovery in the top 20 as the hazard ratio increases: the percentage of generating proteins selected for sparse and distributed signals, and of generating groups with any member selected for correlated signals. Points and bars are means and 95% CIs across the 12 sets of generating proteins. **(B)** Recovery above chance (upper row) and AUC (lower row) for Cox and ridge as the ten-year risk increases from 0.5% to 5% for a hazard ratio of 3.0; points and bars as in (A). ProLM uses the frozen encoder.

At the larger effects, low recovery was not a failure to detect the signal. The fitted AUC increased with the hazard ratio for all methods, from a mean of 0.45–0.53 across the null outcomes, depending on the method. For ProLM, it increased from 0.52–0.54 at a hazard ratio of 1.5 to 0.65–0.69 at 3.0, across the three signal structures (Supplementary Figure 1), while recovery remained close to zero (Supplementary Table S8). A model can thus learn to predict a signal without the ranking reflecting the source.

More events improved identification with little change in prediction. Increasing the ten-year risk from 0.5% to 5% at a hazard ratio of 3.0 increased the number of training events from around 180 to around 1,800. For correlated signals, this increased the recovery above chance for Cox from 55 to 85 percentage points (pp), but only increased its AUC from 0.766 to 0.782. For distributed signals, it increased the recovery above chance from 68 to 99 pp and the AUC from 0.743 to 0.774. Ridge showed the same pattern (Figure 4B). At a ten-year risk of 5%, Cox selected every generating protein or group in all 12 sets of each signal structure (for correlated groups, 85 pp above a chance recovery of 15%). Correlated and distributed signals thus required more events to recover, but were recoverable. Recovery improved by around 30 pp with only a 0.02 to 0.03 change in the AUC, showing that the reliability of a selection cannot be judged from predictive performance and must be measured directly.

We also found that methods with similar performance in prediction had differences in what they recovered. Among the 108 simulated outcomes with a signal, there were 130 pairs of fits of Cox, ridge, and XGBoost with test AUCs within 0.025 on the same outcome. In 32 of these, recovery above chance differed by more than 20 pp. Among the 100 matching pairs with ProLM, ProLM had the lower recovery above chance in 92 of them (Supplementary Figure 2).

We found that the agreement between methods was an informative signal. Across the three signal structures at hazard ratios of 2.25 and 3.0, 1.0–7.6% of proteins selected by only one of Cox, ridge, and XGBoost were generating proteins or members of a generating group, compared to 7.9–28.0% of proteins selected by two methods and 48.3–75.0% of proteins selected by all three (Supplementary Table S9). Comparing distinct modelling approaches therefore improved precision in these simulations: a protein selected by all three was far more likely to be a source of risk or one of its strong correlates.

### 3.5 Selected proteins can predict risk without identifying its source

A panel can carry a signal without containing the source of the signal. At a hazard ratio of 3.0, the panels selected by Cox reconstructed a median of 100%, 88% and 84% of the variance of the generating score for sparse, correlated and distributed signals, and the panels selected by ridge and XGBoost reconstructed 66–96% (Figure 5B). However, 20 proteins selected at random reconstructed 17%, 40% and 15% of the variance, as many proteins are correlated with the proteins generating the risk. The panels selected by ProLM contained almost none of the generating proteins, and reconstructed 27%, 55% and 17% of the variance. Of its eight panels for correlated signals that did not contain any generating group, five reconstructed more than half of the score.

**Figure 5.**
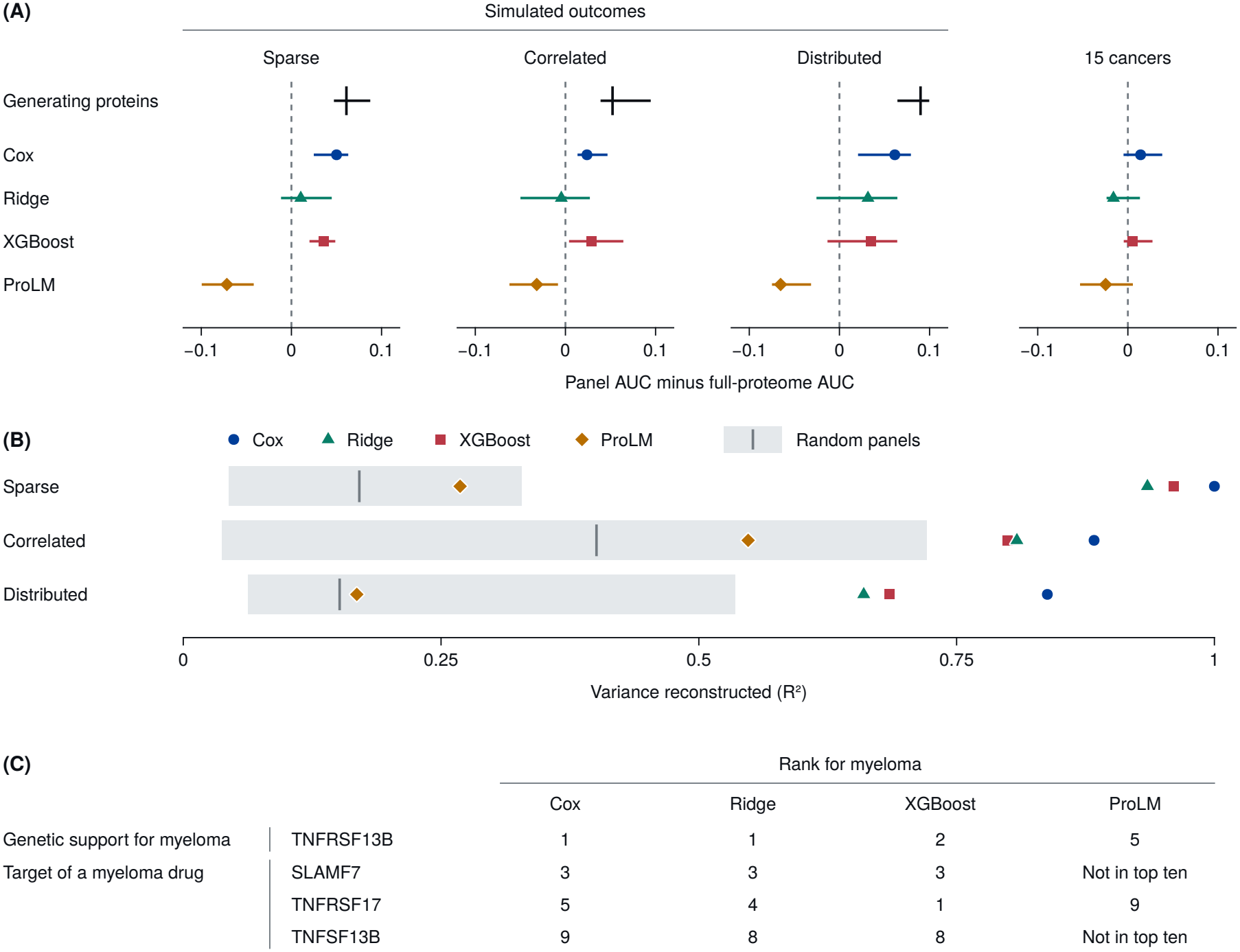
Selected panels carry the signal without containing its source. (A) Test AUC of a ridge model fitted on a panel minus that of a ridge model fitted on the full proteome, both with age and sex: for simulated outcomes at a hazard ratio of 3.0, a panel of the generating proteins (black) and the panel of up to 20 proteins selected by each method; for the 15 cancers, the consensus panel of 20 proteins selected by each method. Symbols and bars are medians and interquartile ranges over the 12 sets of generating proteins or the 15 cancers, and the dashed lines mark no difference. **(B)** Fraction of the variance of the generating score (*R* ^2^) reconstructed in test participants by the panel selected by each method at a hazard ratio of 3.0, as the median across 12 sets. Grey bands are the central 95% range of 1,000 random panels of 20 proteins for each set, pooled across the 12 sets, with a tick at the median. **(C)** Rank in the consensus top ten for myeloma for each method of the four proteins with independent support: genetic support for myeloma or being the target of a drug that is approved or has reached late-stage clinical trials.

However, knowing the generating proteins still mattered for prediction. A panel of the generating proteins predicted better than the full proteome, with a median improvement in AUC of 0.052–0.090 across the three signal structures. It also outperformed the panel selected by a method in 137 of 144 comparisons (four methods on the 36 outcomes simulated at a hazard ratio of 3.0; Figure 5A).

In the cancers, we compared the consensus panel of each method, the 20 proteins it most often selected across the 20 refits, with the full proteome. The median difference in AUC was 0.003 across the 60 panels (interquartile range -0.031 to 0.027), with a median of 0.014 for Cox, 0.005 for XGBoost, -0.016 for ridge and -0.025 for ProLM (Figure 5A). A 20-protein panel thus matched or was close to the full proteome: 41 of the 60 panels lost no more than 0.02 in AUC.

### 3.6 External evidence can support protein selections

The consensus top-20 lists were enriched for drug targets. Of the 293 to 296 selections by each of Cox, ridge, and XGBoost that could be matched to a gene across the 15 cancers, nine were a target of a drug that was approved or in late-stage clinical trials for the same cancer; for ProLM, it was five of 292. After accounting for the extent to which each protein and cancer had been studied, this was 1.4–1.6 pp more than expected for the three methods (*q* = 0.029 for all three) and 0.6 pp more for ProLM (*q* = 0.15; Supplementary Table S10).

The enrichment was driven by myeloma, which contributed three of the nine supported selections for each of the three methods. Excluding myeloma, the enrichment was 0.5–0.8 pp and was not significant after adjustment (*q* = 0.33–0.38; Supplementary Table S11).

In myeloma, four of the top ten proteins selected by each of Cox, ridge and XGBoost had independent support in Open Targets (Figure 5C) (Buniello et al., 2025). SLAMF7 is the target of elotuzumab, and TNFRSF17 (B-cell maturation antigen) is the target of several approved therapies, including teclistamab and idecabtagene vicleucel. TNFSF13B is the target of tabalumab, which has reached late-stage clinical trials, and TNFRSF13B, which was the first or second most important protein selected by all three methods, has genetic support for myeloma. The myeloma selections thus include established treatment targets alongside candidates with late-stage clinical or genetic support.

Overlap with known targets varied across cancers and did not follow either target availability or predictive gain. Of the 2,877 assays that could be matched to a gene, 25 measured a target with clinical evidence for myeloma, 67 for breast cancer, 16 for lymphoma, and five for leukaemia. The three methods selected three of these proteins in myeloma, at most one in breast cancer and in lymphoma, and none in leukaemia, despite proteins improving the AUC of age and sex by 0.130 for Cox in leukaemia (Figure 2B; Supplementary Table S11).

Genetic evidence was a weaker signal: five to seven selections per method matched a genetic association and no enrichment was significant after adjustment (smallest *q* = 0.072; Supplementary Section S6).

## 4. Discussion

Predictive ability did not imply that a method had found the proteins carrying cancer risk, nor did reproducible selection. Four methods had median AUCs within 0.05 of each other across 15 cancers, but the three conventional methods had a median of less than half of their top 20 proteins in common, and the method with the highest median stability, ProLM, had almost none in common with them. In the simulations, recovery of the source of risk ranged from almost all of a sparse signal to almost none, depending on the method, effect size, signal structure, and number of events. Prediction and identification are therefore distinct properties of a method that must be evaluated separately.

A model developed for prediction does not necessarily distinguish a source of risk from its correlates, because both can carry the same information. Different models can achieve similar predictive performance with different features (Fisher et al., 2019), and in breast cancer, different gene lists have long been shown to give similar accuracy (Ein-Dor et al., 2005). In our simulations with correlated signals, panels containing none of the generating proteins reconstructed a substantial part of the generating score, and 20 random proteins reconstructed a median of 40% of its variance. For a predictive assay this may not matter, and it may even be preferable to use correlates if they are easier to measure. For a therapeutic target, however, it is decisive, because correlation does not provide a basis for intervention: a protein can rank highly in a risk score and still be a poor drug target.

In our simulations, increasing the event rate improved identification substantially while changing the AUC little. Going from the lowest to the highest event rate, the AUC of Cox only increased by 0.02 to 0.03 for correlated and distributed signals, but its recovery above chance increased by about 30 pp. At the highest event rate, Cox recovered all generating proteins or groups. Thus, a study may be well-powered for prediction, but not for identification. We recommend that researchers check whether their study has enough events to trust the selection at the expected effect size. This can be estimated on the study data itself by simulating outcomes based on known proteins.

A second practical check is to compare models that make different assumptions. In our simulations, for the stronger signals, 48% to 75% of the proteins selected by all three of Cox, ridge, and XGBoost were generating proteins or members of their groups, compared with only 1% to 8% of the proteins selected by only one. Model agreement is not a replacement for a recovery test, as it cannot tell how much of the signal is missed. However, it did come with a large gain in precision and only requires that more than one type of model is fitted to the same outcome.

We included ProLM because pretraining can provide structure that improves prediction when cases are few. Used as a pretrained embedding with a fixed encoder, it captured predictive signal but did not outperform regression. Its attributions were strongly influenced by the representation: its lists were as stable as ridge’s, but a median of 5 to 7 of its top 20 selections recurred between unrelated outcomes, and mean recovery remained below 10%. The same classifier and attribution applied to random projections of the proteins produced stable lists that recurred between outcomes, indicating that this behaviour is not specific to pretraining (Supplementary Table S4). A representation that aids prediction can therefore bias attribution, and a pretrained model needs to be evaluated not only on whether its features transfer for prediction, but also on whether explanations based on them identify what matters for a new outcome.

Even if a method recovers the proteins that carry risk in plasma, its selections are limited by the view of disease that plasma provides. This was most clear in the three haematological cancers, where the proteome added the most value over age and sex (median increase in AUC of 0.197 for Cox, compared to 0.017 in the 12 solid cancers). In myeloma, a cancer of plasma cells, the top markers include proteins established in the biology and treatment of the disease (Carrasco-Zanini et al., 2024; Fieggen et al., 2025), and myeloma was responsible for most of the enrichment for drug targets. In the other cancers, selections that were predictive, stable, and shared between methods rarely matched known targets: in lymphoma, despite a strong signal and 16 measurable targets, at most one was selected and in leukaemia, none of the five measured targets was selected. Genetic associations provide a second view of the same biology, but matched even more rarely, with no clear basis for the difference. A marker in plasma is therefore not necessarily a point of intervention. Overlap with a known target, as in myeloma, supports testing that candidate; for a selection without external evidence, the plasma data alone cannot tell if it is a new target or a correlate.

### 4.1 Considerations for advancing a selection

Before committing resources to a candidate, test the method that selected it (Table 2). First, verify that the proteome adds predictive signal beyond simple demographic predictors such as age and sex. For a risk prediction panel, fix the selected set and compare it to the full proteome in held-out participants. For a proposed target, verify that the rankings are specific to the outcome, that different models agree on the candidate, that independent evidence supports it where such evidence exists, and that the method recovers known signals at the expected effect size and event number. Simulation tools such as PyPlasmode can run this recovery test on an investigator’s own data with any model and attribution method. If a method predicts well but does not recover the known proteins in simulation, it yields a candidate panel rather than a target list and can be revised before committing resources.

**Table 2.** Summary of the evidence for the proteins selected by each method. Higher values indicate stronger support. The recovery row is from the simulations at a hazard ratio of 3.0; all other rows summarise the 15 cancers. A gain over age and sex has a 95% CI above zero. Panels and the full proteome are compared by the test AUC of a ridge model with age and sex. Drug targets are selections matched to a gene that are targets of approved or late-stage treatments for the same cancer.

|  | Cox | Ridge | XGBoost | Frozen ProLM |
|---|---|---|---|---|
| Do the proteins add to age and sex?<br>*Cancers with a gain in AUC* | 40% | 33% | 40% | 27% |
| Is the selection specific to the outcome?<br>*Median share of top 20 not in another cancer’s list* | 100% | 100% | 95% | 65% |
| Does the method recover a known signal?<br>*Mean recovery (%): sparse / correlated / distributed* | 97 / 65 / 70 | 90 / 58 / 59 | 82 / 50 / 43 | 5 / 8 / 1 |
| Does a 20-protein panel keep the prediction?<br>*Cancers with panel AUC ≥ full proteome* | 73% | 47% | 67% | 27% |
| Is there independent evidence?<br>*Selections that are drug targets for the same cancer* | 3.0% | 3.1% | 3.1% | 1.7% |

### 4.2 Limitations

Our benchmark evaluates each method as a whole and does not separate the model, its tuning, and its importance measure, except for a check with permutation importance in a subset of cancers. We evaluate ProLM as a pretrained embedding with a fixed encoder, and only compare fine-tuning to the frozen encoder for two cancers (Supplementary Section S3), so our conclusions for selection are specific to the frozen encoder. Additionally, the published disease models of ProLM were trained and evaluated to distinguish cases from healthy controls (Qiu et al., 2026), which is a different task from predicting ten-year risk among all eligible participants (Supplementary Table S3B). Two factors may favour ProLM: potential overlap of its pretraining participants with our test set, and the use of STRING in both the model and the distributed simulations. Furthermore, our benchmark uses a single cohort in which some cancers have few test events, limiting precision within a cancer, and the contrast between haematological and solid cancers is based on only three haematological cancers.

The simulations are limited to linear signals, in which each generating protein has a linear effect of the same magnitude on the log hazard. PyPlasmode can also simulate threshold and interaction effects and proteins that contribute unequally, and these would show whether more flexible models recover such signals better. However, linear signals are the necessary first test: they are the form of signal that the regression models assume, so the shortfalls in recovery by these models are not due to a mismatch between model and signal. Linear proteomic risk scores have also come within 0.02 of neural networks in 15-year C-index for 14 of 27 common diseases in the UK Biobank (Smith et al., 2025), and in our cancers, boosted trees did not improve on the better regression model in 14 of 15. Furthermore, recovering a simulated signal does not make a selected marker causal for cancer. The risk in the simulations comes from measured plasma proteins, and when the proteins that drive a cancer are not measured in plasma, every method can only select their circulating correlates.

### 4.3 Conclusion

Predictive performance is not sufficient to identify cancer biomarkers. A useful risk model can select informative and reproducible markers that are not necessarily the source of the signal. Before advancing a selection, researchers should test what their modelling and explanation method can recover, using simulation tools such as PyPlasmode to generate outcomes from known proteins in their own data, and then look for independent biological support. New discovery methods should be evaluated on identification as well as prediction.

## Data availability

The UK Biobank data used in this study are available via application directly to the UK Biobank (https://www.ukbiobank.ac.uk).

## Code availability

PyPlasmode 1.2.1 is available under the BSD 3-Clause licence, with documentation and worked examples for generating simulated outcomes and evaluating protein recovery, from GitHub (https://github.com/BradSegal/PyPlasmode/releases/tag/v1.2.1) and PyPI (https://pypi.org/project/pyplasmode/1.2.1/), and is archived at https://doi.org/10.5281/zenodo.24518249.

## Author contributions

BS conceived the study, developed the software and performed the analyses. GS provided tools for cohort construction and incident-disease ascertainment. JF contributed to study design and evaluation. DB, DC and LC supervised the study.

## Acknowledgements

This research has been conducted using the UK Biobank Resource under Application Number 83801. This work used data that were provided by patients and collected by the National Health Service (NHS) as part of their care and support. We thank the participants and staff of UK Biobank.

## AI assistance

GPT 5.6 Sol, GPT 6 Astra and Claude Fable 5.1 were used for manuscript review, simulated peer review and editing. The same models assisted the development of PyPlasmode as an independent software library, including testing edge cases and improving performance.

