## Supplement for "Predictive performance is not enough to identify cancer biomarkers"

### Supplementary methods and results

Abbreviations: AUC, area under the receiver operating characteristic curve; CI, confidence interval; HR, hazard ratio; ICD, International Classification of Diseases; pp, percentage points.

#### S1. Cohort and outcome definitions

Cancers were defined by groups of ICD-10 codes (Supplementary Table S1). ICD-9 coded records were included if UK Biobank provided an unambiguous mapping to the same group. Registry records were considered incident primary cancers if the tumour behaviour (UK Biobank Data-Field 40012) was coded as malignant at the primary site; records coded as benign, uncertain, in situ, microinvasive or metastatic, and records without a behaviour code, were not considered. Hospital diagnoses were identified by their ICD codes alone.

**Supplementary Table S1 | Diagnostic groups.** ICD-10 codes and sex eligibility for each cancer. A prefix includes all subcodes.

| Cancer | ICD-10 prefixes | Eligible sex |
| --- | --- | --- |
| Bladder | C67 | All |
| Breast | C50 | Female |
| Colorectal | C18, C19, C20 | All |
| Head and neck | C00–C14, C30–C32 | All |
| Kidney | C64, C65 | All |
| Leukaemia | C91–C95 | All |
| Lung | C33, C34 | All |
| Lymphoma | C81–C88 | All |
| Melanoma | C43 | All |
| Myeloma | C90 | All |
| Oesophageal | C15 | All |
| Ovarian | C56 | Female |
| Pancreatic | C25 | All |
| Prostate | C61 | Male |
| Uterine | C54, C55 | Female |

Outcomes were derived from cancer registry and hospital records. Cancer-free participants who were censored before ten years could not be included in the classification models (Supplementary Table S2).

**Supplementary Table S2 | Cancer populations.** Number of eligible participants and incident events over follow-up for each cancer, number and percentage of all ten-year cases that were only recorded in the hospital data (counts below 10 are not shown), and number and percentage of eligible training participants who were censored before ten years without cancer and were excluded from the classification models. The number of test events by ten years is shown in Figure 2A.

| Cancer | Eligible participants | Incident events | Hospital-only ten-year cases, n (%) | Excluded from classification models, n (%) |
| --- | --- | --- | --- | --- |
| Bladder | 52,834 | 392 | 164 (57.5%) | 2,298 (6.2%) |
| Breast | 27,495 | 1,110 | 39 (4.6%) | 784 (4.1%) |
| Colorectal | 52,650 | 855 | 51 (8.8%) | 2,188 (5.9%) |
| Head and neck | 52,861 | 205 | 19 (13.5%) | 2,316 (6.3%) |
| Kidney | 52,877 | 238 | 23 (13.5%) | 2,311 (6.3%) |
| Leukaemia | 52,875 | 214 | 39 (23.5%) | 2,300 (6.2%) |
| Lung | 52,880 | 671 | 44 (9.8%) | 2,114 (5.7%) |
| Lymphoma | 52,768 | 363 | 35 (13.6%) | 2,272 (6.2%) |
| Melanoma | 52,693 | 449 | 39 (12.5%) | 2,315 (6.3%) |
| Myeloma | 52,921 | 176 | 26 (19.8%) | 2,314 (6.3%) |
| Oesophageal | 52,926 | 200 | 26 (19.4%) | 2,291 (6.2%) |
| Ovarian | 28,473 | 160 | 26 (21.0%) | 876 (4.4%) |
| Pancreatic | 52,937 | 192 | 21 (16.4%) | 2,284 (6.2%) |
| Prostate | 23,997 | 1,485 | 32 (3.0%) | 1,276 (7.6%) |
| Uterine | 28,417 | 197 | <10 | 908 (4.6%) |

The largest difference in ten-year incidence in the test set was for prostate cancer: 4.23% when deaths before cancer were censored (one minus the Kaplan–Meier estimate) and 4.07% when they were treated as a competing event (Aalen–Johansen estimate).

#### S2. Model tuning and uncertainty

Regularised Cox regression was fitted using `CoxnetSurvivalAnalysis` in scikit-survival (Pölsterl, 2020; Simon et al., 2011) and tuned using five-fold cross-validation over three L1 mixing proportions (0.05, 0.50 and 0.95) with a decreasing path of penalties from the smallest penalty that sets all coefficients to zero to one hundredth of that. Both ridge models were tuned using five-fold cross-validation over nine values of inverse regularisation strength, one for each order of magnitude ($C = 10^{-4}, \ldots, 10^{4}$). Median imputation and standardisation were estimated in the training data for these regression models.

For XGBoost, 50 configurations were sampled without replacement from all combinations of tree depth (2, 3, 4, 6), learning rate (0.01, 0.03, 0.05, 0.1), minimum child weight (1, 5, 10, 25), row sampling (0.6, 0.8, 1), feature sampling (0.25, 0.5, 0.75, 1), minimum split loss (0, 0.5, 2), L1 regularisation (0, 0.1, 1) and L2 regularisation (1, 10, 50). Training was stopped after 100 rounds without improvement, with a maximum of 3,000 boosting rounds.

Confidence intervals for predictions are percentile intervals from 1,000 resamples of test participants, shared between methods and refits, with the fitted models kept fixed. Paired gains over age and sex with 95% participant intervals are shown in Figure 2B.

#### S3. ProLM inputs, attribution and fine-tuning

ProLM’s encoder (Qiu et al., 2026) was provided with inputs in the order of the list of 2,885 proteins released with the model (https://github.com/Qiu-Shizheng/ProLM/blob/c2332caae0bac6f0e566d913ec3b39dc67c8ecb2/resources/protein_order.txt). The protein measurements, assay identifiers, stored sequence features, and both rows and columns of the protein relationship matrix were aligned to this order. The relationship matrix was reconstructed from STRING (Szklarczyk et al., 2025), with combined scores divided by 1,000; assays with multiple protein components were assigned the maximum relationship between them, and unresolved relationships were set to zero. The encoder processes proteins in six ordered groups of up to 512, and produces a feature vector for each group, which we averaged per participant.

Integrated gradients were calculated using Captum with eight Gauss-Legendre steps from the training mean proteome, which was recalculated for each refit (Kokhlikyan et al., 2020; Sundararajan et al., 2017). Similar top-20 lists were obtained with more integration steps and a different sample of validation participants.

To compare a frozen and fine-tuned encoder, we trained a linear classifier on the encoder output with age and sex using gradient descent for 40 epochs and selected the epoch with the highest validation AUC; this classifier was separate from the ridge model of the main benchmark. Fine-tuning updated the last eight layers of the encoder. For breast cancer and myeloma we trained three pairs of models, each pair on the same training subsample (Supplementary Table S3A). For breast cancer, the stability of the top 20 proteins was 0.782 when the encoder was frozen and 0.060 after fine-tuning.

Discrimination is also sensitive to the choice of control group. ProLM’s published evaluation distinguishes people who develop a disease from healthy controls (Qiu et al., 2026), whereas our benchmark predicts ten-year risk among all eligible participants. For breast cancer, we compared the AUC of a single protein-only ProLM model trained using the published workflow against different comparison groups (Supplementary Table S3B). Healthy controls had no recorded cancer and none of the 12 other diseases studied in the published evaluation. Restricting the control group to women reduced the AUC by 0.180 (95% CI 0.160 to 0.201). Comparing cases and controls within five-year age bands to account for age differences further reduced the AUC by 0.051 (0.031 to 0.072). Against a male-only control group, the AUC was 0.995.

**Supplementary Table S3 | Frozen and fine-tuned encoders for breast cancer and myeloma and control group selection for breast cancer.** **(A)** Median paired difference in test AUC (fine-tuned minus frozen) across three pairs of models, with a 95% CI from shared resamples of participants. **(B)** AUC of a single protein-only model for breast cancer against different comparison groups. The three case-control comparisons used the same cases and shared resamples of participants; the cohort comparison used breast cancers diagnosed within ten years.

**(A) Paired fits**

| Cancer | Paired difference (95% CI) |
| --- | --- |
| Breast | -0.00025 (-0.028 to 0.028) |
| Myeloma | -0.034 (-0.093 to 0.017) |

##### (B) Comparison groups in breast cancer

| Comparison | AUC (95% participant interval) |
| --- | --- |
| Healthy controls of both sexes | 0.740 (0.709 to 0.767) |
| Healthy female controls | 0.560 (0.510 to 0.604) |
| Healthy female controls, comparing women within the same five-year age band | 0.508 (0.459 to 0.554) |
| All eligible women, ten-year risk (this study) | 0.509 (0.457 to 0.563) |

To determine if pretraining is necessary to see the behaviour of ProLM’s rankings, we fitted the same ridge model and performed the same attribution on representations of the 2,885 proteins without pretraining: the first 768 principal components of the training measurements and three random projections of the proteins into 768 dimensions, each a matrix of independent normally distributed values that was fixed across outcomes and refits. Imputation, age and sex inclusion, penalty search, attribution participants, and selection calculations were the same as ProLM (Supplementary Table S4). Attributing through a fixed representation of the proteins can therefore yield stable lists that recur across outcomes yet recover little of a known signal, with or without pretraining.

**Supplementary Table S4 | Same probe on representations without pretraining.** Median stability across 15 cancers, median number of proteins shared between top-20 lists for two cancers or for a cancer and a simulated outcome at a hazard ratio of 3.0, and mean recovery and test AUC across 12 sets at a hazard ratio of 3.0 for sparse, correlated and distributed signals respectively. Ridge on the proteins is the ridge model of the main benchmark, fitted on all 2,923 proteins and ranked by standardised coefficients.

| Representation | Median stability | Shared between cancers | Shared with simulated outcomes | Recovery at HR 3.0 (%) | Mean AUC at HR 3.0 |
| --- | --- | --- | --- | --- | --- |
| ProLM encoder, frozen | 0.583 | 7 | 5 | 5.0 / 8.3 / 0.8 | 0.650 / 0.686 / 0.648 |
| Principal components | 0.507 | 2 | 2 | 26.7 / 20.0 / 15.0 | 0.632 / 0.633 / 0.627 |
| Random projections, range | 0.577–0.581 | 4–5 | 4 | 16.7–18.3 / 16.7–20.0 / 3.3–6.7 | 0.686–0.692 / 0.698–0.706 / 0.652–0.659 |
| Ridge on the proteins | 0.466 | 0 | 0 | 90.0 / 58.3 / 59.2 | 0.714 / 0.718 / 0.689 |

#### S4. Stability, list sizes and agreement

A list is the top 20 proteins by non-zero importance. If the last positions are tied between several proteins, each is weighted by the probability that it would be selected if the tie were broken randomly. The variance in the stability estimator is then

$$E(s_j^2) = \frac{\sum_m q_{mj} - M^{-1} \sum_m q_{mj}(1 - q_{mj}) - M^{-1}(\sum_m q_{mj})^2}{M - 1},$$

where $q_{mj}$ is the probability of selecting protein $j$ in refit $m$ and $M$ is the number of refits. The fraction shared between two lists is the number of proteins in both lists divided by the size of the smaller list, retaining proteins tied at the boundary. Any remaining ties in a consensus panel were broken alphabetically by assay name.

Cox selected fewer than 20 proteins in 114 of its 300 fits, spread over 12 of the 15 cancers, and no protein in 17 fits. XGBoost selected fewer than 20 in 16 fits, in four cancers, and at least four proteins in all fits. Ridge and ProLM selected 20 proteins in all fits.

**Supplementary Table S5 | Protein signal, stability and agreement.** Spearman correlation between gain in AUC over age and sex and list properties across 15 cancers.

| Property of the selections | Cox | Ridge | XGBoost | ProLM |
| --- | --- | --- | --- | --- |
| Stability | 0.55 | 0.40 | 0.80 | 0.67 |
| Mean proteins shared with other methods | 0.71 | 0.79 | 0.74 | 0.49 |

To test if the importance measure explains differences between methods, we ranked all four models by permutation importance, the reduction in AUC when the values of a protein are permuted, across three refits on the same training subsamples for each of breast cancer, lung cancer, melanoma and myeloma. Each refit ranked the same set of candidate proteins, the union of the consensus top-20 lists of the four methods for that cancer (49 to 68 proteins). Two random lists drawn from the same set of $N$ candidates will on average share the product of their list sizes divided by $N$ ($400/N$ for two lists of 20). We used the achieved list size for each list, counting fractional selections in the case of ties, and subtracted the chance overlap before taking the median (Supplementary Table S6).

**Supplementary Table S6 | Rankings with a common importance measure.** Median number of proteins shared between top-20 lists of two methods using their usual importance measure and using permutation importance, and the excess over the number expected by chance. Each row pools three pairs of methods, four cancers and three refits.

| Method pairs | Usual overlap | Permutation overlap | Usual above chance | Permutation above chance |
| --- | --- | --- | --- | --- |
| Pairs among Cox, ridge and XGBoost | 10.0 | 10.0 | 4.3 | 3.2 |
| Pairs with ProLM | 2.0 | 8.4 | -4.4 | 1.0 |

**Supplementary Table S7 | Proteins shared between lists for different outcomes.** Median number of proteins shared between the top-20 lists of a method across 105 cancer pairs and 540 cancer–simulation pairs for each hazard ratio.

| Comparison | Cox | Ridge | XGBoost | ProLM |
| --- | --- | --- | --- | --- |
| Cancer pairs | 0 | 0 | 1 | 7 |
| Cancer–simulation, HR 1.5 | 0 | 0 | 0 | 6 |
| Cancer–simulation, HR 3.0 | 0 | 0 | 0 | 5 |

#### S5. Simulation signals and recovery

Sparse signals were generated from five proteins such that the absolute value of the Spearman correlation between any pair of proteins was at most 0.20. Correlated signals were generated by first grouping proteins such that the absolute value of the Spearman correlation between any pair of proteins in a group was at least 0.70 using complete-linkage clustering, then randomly sampling one protein from each of five groups. Spearman correlations were computed on 5,000 randomly selected training participants for proteins with at least 95% of measurements observed, without reference to any outcome. Functional modules were formed from the STRING network of functional relationships with a combined score of at least 700 (Szklarczyk et al., 2025) by weighted Leiden clustering at a resolution of 1.0 (Traag et al., 2019); retaining modules with 5 to 500 measured proteins gave 14 modules covering 2,449 proteins. Distributed signals were generated from ten proteins in a single functional module.

For a given set of generating proteins $T$, each protein $j$ was standardised to $z_{ij}$ for participant $i$ after imputing missing values with the median, and assigned a weight $w_j$ of either positive or negative one, with the sign drawn at random. All generating proteins are therefore treated as equally important: their coefficients have equal magnitude and recovery counts each of them equally. Signals in which proteins contribute unequally are an extension that PyPlasmode supports. The generating score was given by

$$g_i = \sum_{j \in T} w_j z_{ij}, \qquad s_i = \frac{g_i - \bar{g}}{\mathrm{SD}(g)}.$$

Models were fitted on the measurements as observed with missing values. Event times followed a proportional hazards model with a constant baseline hazard calibrated to the ten-year risk, and censoring was independent of the score.

The recovery of a given list is defined as the fraction of generating proteins it selects,

$$R = \frac{\sum_{j \in T} m_j}{|T|},$$

where $m_j$ is one if the protein is selected, zero if it is not, and a fraction if the protein is tied at the boundary. For correlated signals, a group is considered recovered if any of its members are selected.

If a list selects proteins from large correlated groups, it is expected to recover more by chance. Every protein belongs to one of the correlated groups defined above; a protein without a strong correlate, or with fewer than 95% of measurements observed, forms a group of one. The chance recovery is the recovery expected if the selections of the list were reassigned at random among proteins in groups of similar size (one, two to four, five to nine, or ten or more members), keeping the number of selections in each size class. The recovery above chance is then the difference between the recovery and the chance recovery.

**Supplementary Table S8 | Recovery by effect size.** Mean recovery in the top 20 across 12 sets of generating proteins per structure: of the generating proteins for sparse and distributed signals, and of the generating groups (at least one member selected) for correlated signals. Pointwise 95% percentile intervals for recovery above chance are from 9,999 resamples of the generating sets.

| Structure | Method | HR | Recovery (%) | Recovery above chance (percentage points, 95% interval) |
| --- | --- | --- | --- | --- |
| Sparse | Cox | 1.5 | 20.0 | 19.5 (11.2 to 27.8) |
| Sparse | Ridge | 1.5 | 23.3 | 22.7 (16.0 to 29.3) |
| Sparse | XGBoost | 1.5 | 16.7 | 16.0 (7.6 to 24.4) |
| Sparse | ProLM | 1.5 | 0.0 | -0.9 (-1.1 to -0.7) |
| Sparse | Cox | 2.25 | 76.7 | 76.1 (59.6 to 91.0) |
| Sparse | Ridge | 2.25 | 75.0 | 74.2 (65.8 to 82.3) |
| Sparse | XGBoost | 2.25 | 58.3 | 57.5 (47.5 to 67.5) |
| Sparse | ProLM | 2.25 | 5.0 | 4.2 (-0.9 to 12.4) |
| Sparse | Cox | 3.0 | 96.7 | 96.0 (91.0 to 99.3) |
| Sparse | Ridge | 3.0 | 90.0 | 89.2 (84.2 to 94.3) |
| Sparse | XGBoost | 3.0 | 81.7 | 80.9 (72.4 to 89.3) |
| Sparse | ProLM | 3.0 | 5.0 | 4.3 (-0.7 to 9.4) |
| Correlated | Cox | 1.5 | 6.7 | 2.2 (-2.5 to 7.4) |
| Correlated | Ridge | 1.5 | 6.7 | 5.5 (0.9 to 10.3) |
| Correlated | XGBoost | 1.5 | 3.3 | -1.5 (-7.3 to 4.4) |
| Correlated | ProLM | 1.5 | 1.7 | -2.4 (-6.4 to 1.3) |
| Correlated | Cox | 2.25 | 40.0 | 31.4 (22.3 to 41.0) |
| Correlated | Ridge | 2.25 | 36.7 | 31.4 (20.5 to 42.8) |
| Correlated | XGBoost | 2.25 | 36.7 | 23.0 (12.1 to 35.2) |
| Correlated | ProLM | 2.25 | 3.3 | -3.6 (-8.4 to 2.4) |
| Correlated | Cox | 3.0 | 65.0 | 52.2 (38.7 to 64.3) |
| Correlated | Ridge | 3.0 | 58.3 | 49.6 (40.1 to 59.5) |
| Correlated | XGBoost | 3.0 | 50.0 | 35.8 (19.8 to 52.9) |
| Correlated | ProLM | 3.0 | 8.3 | 0.8 (-6.6 to 9.6) |
| Distributed | Cox | 1.5 | 5.8 | 5.2 (1.9 to 8.6) |
| Distributed | Ridge | 1.5 | 8.3 | 7.7 (2.6 to 13.5) |
| Distributed | XGBoost | 1.5 | 5.0 | 4.3 (0.9 to 8.4) |
| Distributed | ProLM | 1.5 | 0.0 | -0.7 (-0.7 to -0.6) |
| Distributed | Cox | 2.25 | 37.5 | 36.9 (27.0 to 46.9) |
| Distributed | Ridge | 2.25 | 39.2 | 38.5 (31.8 to 45.1) |
| Distributed | XGBoost | 2.25 | 16.7 | 15.8 (9.1 to 22.6) |
| Distributed | ProLM | 2.25 | 0.0 | -0.7 (-0.8 to -0.6) |
| Distributed | Cox | 3.0 | 70.0 | 69.2 (60.1 to 78.3) |
| Distributed | Ridge | 3.0 | 59.2 | 58.4 (50.1 to 66.8) |
| Distributed | XGBoost | 3.0 | 42.5 | 41.7 (32.4 to 50.1) |
| Distributed | ProLM | 3.0 | 0.8 | 0.1 (-0.8 to 1.8) |

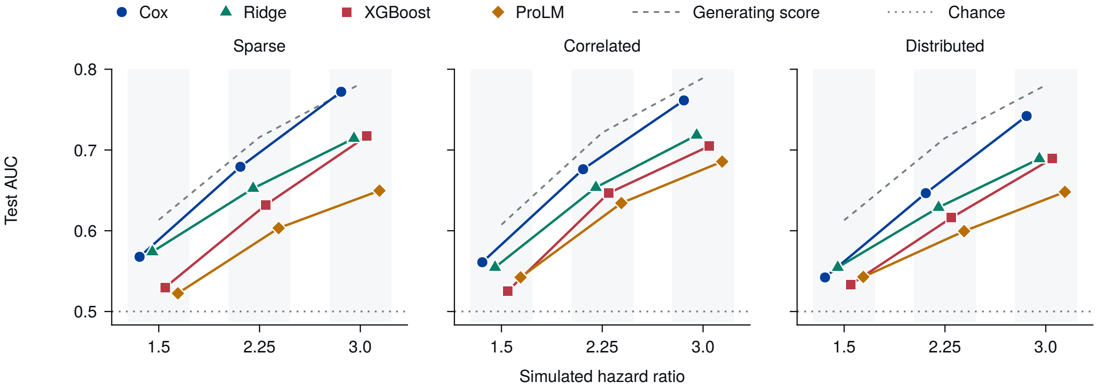


**Supplementary Figure 1. Prediction across the simulations.** Mean test AUC across 12 sets of generating proteins by signal structure and simulated hazard ratio at a ten-year risk of 0.48%. The dashed line is the AUC of the generating score and the dotted line is chance. Shaded bands group the four methods at each hazard ratio, with markers offset for legibility. For the three outcomes with no signal, mean test AUC was 0.45–0.53 by method.

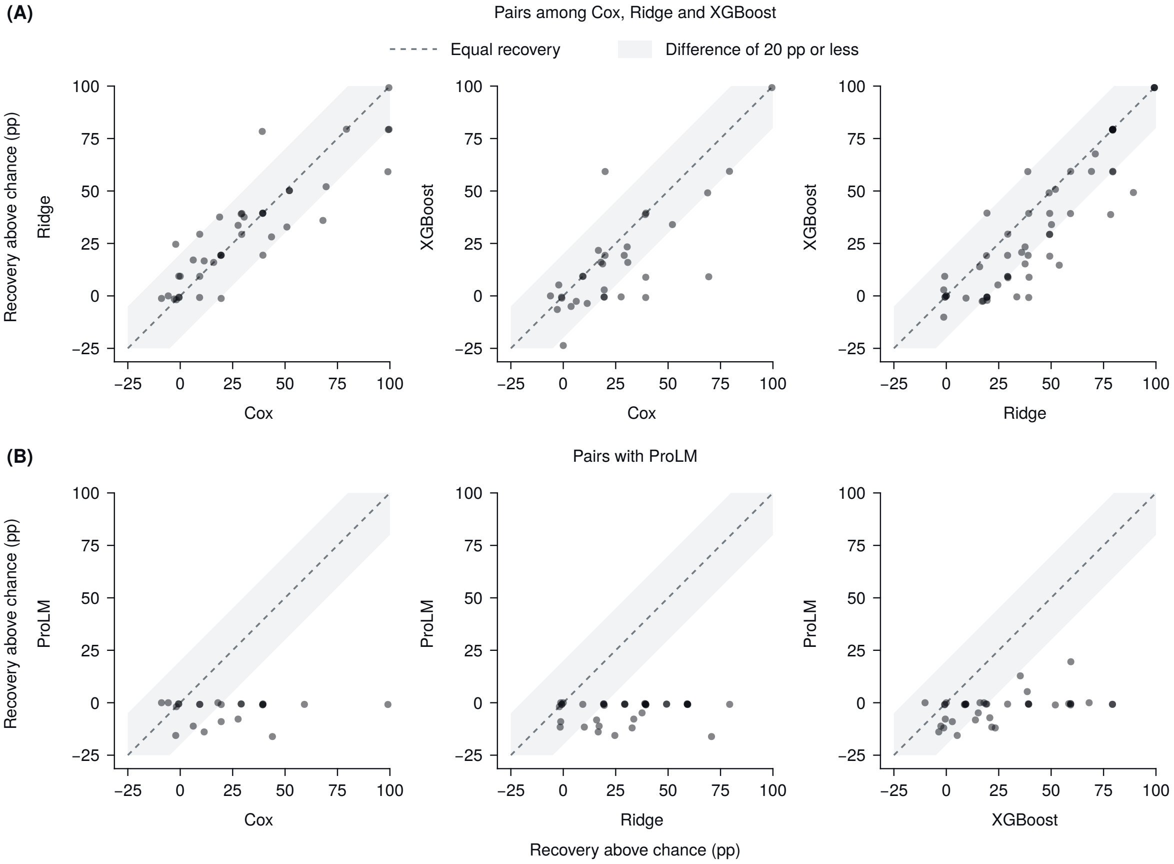


**Supplementary Figure 2. Similar AUC fits can differ in recovery.** Recovery above chance (percentage points, pp) of one method against another for pairs of fits to the same simulated outcome with test AUCs within 0.025. **(A)** Pairs between Cox, ridge and XGBoost. **(B)** Pairs with ProLM. Points on the dashed line have equal recovery, points in the shaded band are within 20 pp, and darker points are multiple pairs at the same position.

**Supplementary Table S9 | Agreement between methods and correctness.** Percentage (count) of proteins selected by one, two, or all three of Cox, ridge, and XGBoost that are generating proteins or members of a generating group.

| Structure | HR | One method | Two methods | Three methods |
| --- | --- | --- | --- | --- |
| Sparse | 2.25 | 3.5 (12/345) | 19.2 (15/78) | 66.7 (28/42) |
| Sparse | 3.0 | 1.0 (3/300) | 7.9 (7/89) | 75.0 (48/64) |
| Correlated | 2.25 | 7.1 (26/367) | 10.8 (10/93) | 48.3 (14/29) |
| Correlated | 3.0 | 7.6 (27/354) | 18.1 (17/94) | 55.0 (22/40) |
| Distributed | 2.25 | 3.3 (11/331) | 23.0 (28/122) | 50.0 (15/30) |
| Distributed | 3.0 | 3.9 (13/334) | 28.0 (26/93) | 71.2 (47/66) |

#### S6. External evidence

We matched the UniProt accession of each assay to a Swiss-Prot entry in Open Targets Platform release 26.06 and then to an Ensembl gene (Buniello et al., 2025). We evaluated assays that matched to exactly one gene; if there was no qualifying record linking that gene to the cancer, we recorded the assay as not supported. We matched cancers by disease ontology. We recorded support as present or absent for each assay and cancer regardless of the number of records. We used the locus-to-gene assignments from the release for genetic support (Mountjoy et al., 2021).

The reference distribution was from Curveball randomisation (Strona et al., 2014) of the matrix of assay–cancer links, as implemented in the R package `vegan`, with 9,999 shuffled matrices from each of 20 independent runs, where each run began after 1,000 steps and kept every 200th matrix. We tested each of the four methods for clinical and locus-to-gene support and adjusted the resulting eight $P$ values together using the Benjamini–Hochberg procedure (Benjamini and Hochberg, 1995).

Genetic support was found for seven, six, five and five selections by Cox, ridge, XGBoost and ProLM respectively. This corresponds to an excess of 1.07, 1.10, 0.35 and 0.56 percentage points beyond expectation ($q$ = 0.089, 0.072, 0.339 and 0.204).

**Supplementary Table S10 | Clinical support in the consensus lists.** Number of supported selections out of those that could be evaluated, excess over expectation and Benjamini–Hochberg adjusted $q$ values for drugs approved or in phase III or IV trials.

| Method | Supported / evaluable | Excess (percentage points) | $q$ |
| --- | --- | --- | --- |
| Cox | 9/296 | 1.51 | 0.0288 |
| Ridge | 9/293 | 1.43 | 0.0288 |
| XGBoost | 9/293 | 1.64 | 0.0288 |
| ProLM | 5/292 | 0.61 | 0.1478 |

**Supplementary Table S11 | Clinical support by cancer and without myeloma.** **(A)** Number of measurable targets among the 2,877 assays matched to a gene, and supported selections out of those that could be evaluated in the top 20 of each method. **(B)** Randomisation test repeated without myeloma with the same adjustment.

**(A) By cancer**

| Cancer | Measurable targets | Cox | Ridge | XGBoost | ProLM |
| --- | --- | --- | --- | --- | --- |
| Bladder | 10 | 0/20 | 0/20 | 0/20 | 0/20 |
| Breast | 67 | 0/20 | 1/20 | 1/19 | 1/20 |
| Colorectal | 39 | 1/19 | 1/18 | 0/19 | 0/20 |
| Head and neck | 8 | 0/20 | 1/18 | 0/20 | 0/20 |
| Kidney | 17 | 0/20 | 0/20 | 0/19 | 0/19 |
| Leukaemia | 5 | 0/20 | 0/20 | 0/20 | 0/19 |
| Lung | 25 | 2/20 | 2/20 | 2/20 | 1/20 |
| Lymphoma | 16 | 0/20 | 0/20 | 1/19 | 0/19 |
| Melanoma | 6 | 0/19 | 0/19 | 0/19 | 0/19 |
| Myeloma | 25 | 3/20 | 3/20 | 3/20 | 1/20 |
| Oesophageal | 18 | 0/19 | 0/19 | 0/20 | 0/19 |
| Ovarian | 27 | 2/20 | 0/19 | 1/19 | 1/20 |
| Pancreatic | 29 | 0/20 | 0/20 | 0/20 | 0/19 |
| Prostate | 49 | 1/20 | 1/20 | 1/19 | 1/19 |
| Uterine | 0 | 0/19 | 0/20 | 0/20 | 0/19 |

**(B) Without myeloma**

| Method | Supported / evaluable | Excess (percentage points) | $q$ |
| --- | --- | --- | --- |
| Cox | 6/276 | 0.67 | 0.3273 |
| Ridge | 6/273 | 0.54 | 0.3766 |
| XGBoost | 6/273 | 0.78 | 0.3273 |
| ProLM | 4/272 | 0.29 | 0.4243 |
